# Oncologic histories associated with tubo-ovarian cancer

**DOI:** 10.64898/2026.12.12.26370328

**Authors:** Avery W. August, Ida Ghlichloo, Nicolas LaScala, Wangpan J. Shi, Andres Roma, Oluwole Fadare, Ramez N. Eskander, Cheryl Saenz, Marni B. Jacobs, Kathleen M. Fisch, Omonigho Aisagbonhi

**Author notes:** These authors contributed equally to this work (Avery W. August, Ida Ghlichloo). These authors supervised this work (Kathleen M. Fisch, Omonigho Aisagbonhi).

## Abstract

**Objective:** Risk assessment for determining eligibility for tubo-ovarian cancer risk-reduction strategies is currently based on personal or close family history of breast, ovarian, prostate and pancreatic cancers. We sought to determine if broadening oncologic histories triggering tubo-ovarian cancer risk assessment has the potential to affect stage at diagnosis, and which additional cancers may potentially be included in the tubo-ovarian cancer risk assessment pool.

**Methods:** We compared oncologic histories and germline pathogenic variant status in early-stage (N=46) versus late-stage (N=244) tubo-ovarian high-grade serous carcinoma patients at our institution. We then compared oncologic histories in surveyed All of Us female participants ≥50 years old with tubo-ovarian cancer (cases; N=1,287) compared to controls without tubo-ovarian cancer (N=99,652). Germline pathogenic/likely pathogenic variant status was evaluated in All of Us female participants ≥50 years old with various cancers compared to female participants without personal or close family history of cancer (N=15,689).

**Results:** Early-stage high-grade serous carcinoma patients were significantly more likely to have concurrent independent primary endometrial cancer or atypical hyperplasia (odds ratio [95% CI]: 13.2 [4.47, 35.6]; p-adj=0.002), and personal histories of breast cancer (4.19 [1.72, 10.0]; p-adj=0.010), but personal histories of other cancers did not differ (p-adj=0.86). All of Us participants with tubo-ovarian cancer were significantly (p-adj<0.05) more likely than controls to report personal histories of a variety of cancers, including endometrial, cervical, thyroid, stomach/esophageal/colorectal/pancreatic, lung/kidney and breast cancers, as well as first-degree family histories of ovarian and cervical cancers. Germline pathogenic variants in *BRCA1, BRCA2, BRIP1, PALB2, RAD51C* and *RAD51D* were significantly more prevalent in participants with ovarian, endometrial, cervical, breast, pancreatic/gastrointestinal, lung/kidney, thyroid, skin, leukemia/lymphoma, sarcoma/bone/brain/head and neck cancers.

**Conclusion:** There are broader cancers associated with clinically significant ovarian cancer-associated germline pathogenic variants and tubo-ovarian cancer risk. Broadening the cancers included in tubo-ovarian cancer risk assessment may be prudent.

## Introduction

Fallopian tube/ovarian (tubo-ovarian) carcinomas, particularly high-grade serous carcinoma, have high mortality rates due to late-stage presentation in most cases [1–2]. There are currently no effective screening strategies for tubo-ovarian cancers. Randomized control trials showed screening with CA-125 and transvaginal ultrasound did not reduce ovarian cancer mortality [3–4]. The U.S. preventative services task force thus recommends against screening for ovarian cancer in asymptomatic women [5].

Risk-reducing salpingo-oophorectomy is the recommended tubo-ovarian cancer prevention strategy in high-risk females and has been associated in improvement in overall survival [6–8]. Indeed, risk-reducing salpingo-oophorectomy led to the discovery of the fallopian tube origins of high-grade serous carcinoma with serous tubal intraepithelial carcinoma and precursor lesions detected in the fallopian tube [9–12]. Current National Comprehensive Cancer Network (NCCN) guidelines recommend risk-reducing salpingo-oophorectomy in females with germline pathogenic variants in *BRCA1, BRCA2, BRIP1, PALB2, RAD51C* and *RAD51D* [13]. Germline testing for these genes is recommended in patients with personal or close family histories of breast, ovarian, prostate and pancreatic cancers [13].

Opportunistic salpingectomy, removal of the fallopian tubes at the time of abdominopelvic surgery for any cause, is the recommended tubo-ovarian cancer prevention strategy in the average risk female population, who no longer desire fertility [6, 14].

The combination of risk-reducing salpingo-oophorectomy and opportunistic salpingectomy likely account for the decline in age-adjusted incidence of ovarian cancer reported between 2000 and 2020; from 14.3 per 100,000 in 2000 to 9.3 per 100,000 in 2020 [15]. However, the incidence plateaued at 10.2 per 100,000 in 2021 and 2023 [15]. Furthermore, despite the current risk-reducing salpingo-oophorectomy and opportunistic salpingectomy recommendations, tubo-ovarian cancer remains the leading cause of death from gynecologic cancers [1, 15].

Given that tubo-ovarian cancer prevention and risk-reduction strategies are currently guided by genetic and familial risk assessment based on oncologic histories, in the current study, we aimed to determine the potential utility of broadening the cancers included in tubo-ovarian cancer risk assessment. To determine if adding more cancers to the indications for tubo-ovarian cancer risk assessment has the potential to affect the stage at tubo-ovarian cancer diagnosis, we compared oncologic histories and germline pathogenic variant status in early and late-stage high-grade serous carcinoma patients at our institution. To determine which additional cancers could potentially be included in the tubo-ovarian cancer risk assessment pool, we compared personal and first-degree family oncologic histories in surveyed All of Us female participants with tubo-ovarian cancer compared to participants without tubo-ovarian cancer. Finally, to confirm the potential clinical utility of broader oncologic histories to identify patients with germline pathogenic variants that confer increased risk for tubo-ovarian cancer, we compared the prevalence of clinically actionable germline pathogenic variants in All of Us participants with various cancers compared to controls without personal or close family history of cancer. We limited our All of Us database queries to female participants 50 years or older for two reasons. 1. Tubo-ovarian cancers most commonly occur in females 50 years or older and 2. Most guidelines already call for genetic testing in patients with cancer who are less than 50 years old; thus, it is the utility of broadening assessment in patients 50 years or older that is in question.

## Methods

In accordance with the journal’s guidelines, we will provide our data for independent analysis by a team selected by the editorial staff for the purposes of additional data analysis or for the reproducibility of this study in other centers, if such is requested.

### Our institution cohort

Study approval was sought from the University of California, San Diego Institutional Review Board (IRB). The study was deemed IRB exempt #810989 and a waiver of individual authorization was approved due to being secondary research meeting the requirements of HIPAA privacy rule 45 CFR 164 section 512(I). The study was a retrospective case (early-stage)-control (late-stage) study. Surgical pathologic findings, patient demographics, personal and first-degree family cancer histories and germline pathogenic variants were compared in early- and late-stage high-grade serous carcinoma patients presenting to our cancer center between January 2014 and July 2024. Data was accessed on 12/24/2025. The authors had access to, but did not record personally identifying information. Patients found to have gynecologic tract-localized carcinoma (TNM stage pT1-2aN0; International Federation of Gynecology and Obstetrics (FIGO) stage I-IIA) on pathological examination of surgically excised specimens were considered early-stage. Patients with regional or distant spread (TNM stage pT2b or higher; FIGO stage IIB-IVB) were considered late-stage. Our study included data from 290 patients (46 early-stage and 244 late-stage) with pathology synoptic reports available. Study inclusion and exclusion criteria are presented in S1 Fig.

### Handling of missing data

Personal and first-degree family oncologic history information was available in all 46 early-stage high-grade serous carcinoma patients. Personal oncologic history information was unavailable in 3 of 244 late-stage patients (1.2%) while first-degree family oncologic history information was unavailable for 9 of 244 late-stage patients (3.7%). Since these accounted for less than 5% of the study population, missing data was handled using complete case analysis.

Statistical analyses were performed using GraphPad Prism (version 9.4.1); p values were calculated using Fisher’s exact test for categorical variables and t-test (with Welch’s correction) for normally distributed parametric data. False discovery rate adjustment of p-values was performed using Benjamini, Krieger and Yekutieli two-stage linear step-up procedure with Q: 5% to yield adjusted p-values (q-values). Confidence intervals for odds ratios were computed using Baptista-Pike or Woolf logit interval. All statistical tests were two-sided with values <0.05 considered statistically significant.

### All of Us cohorts

#### Cohort for oncologic histories

The All of Us project is led by the National Institutes of Health and aims to create a diverse and rich dataset of health information from ≥ 1 million participants [16]. The All of Us researcher workbench and data explorer allows for searches and participant data exploration based on cohort filters. Data was last accessed 12/7/2026. The authors had no access to information that could identify individual participants.

##### Cases

We filtered our case cohort based on condition codes: “Primary malignant neoplasm of fallopian tube”, “Malignant tumor of fallopian tube”, “Malignant tumor of ovary”, “Primary malignant neoplasm of ovary”, “Primary malignant neoplasm of right ovary”, “Primary malignant neoplasm of left ovary”, “Primary high grade serous adenocarcinoma of ovary”. We overlapped this set with participants who had completed cancer health history surveys with self-reported histories of ovarian cancer – personal and family health history survey: including yourself, who in your family has had ovarian cancer - self. As ovarian cancer only affects biologic females, we limited our study to participants of female sex (Sex assigned at birth: female), who were 50 years or older (age 50-120 years). We also limited our study to participants who had whole genome sequencing data available. Our cases included 1,287 female participants age 50 years or greater, with tubo-ovarian cancer (S2 Fig).

##### Controls

Our control cohort included participants of female sex aged 50 years and above who had completed cancer health history surveys and had whole genome sequencing data available. We excluded participants with tubo-ovarian cancers based on condition codes and self-reported personal health history. Our controls included 99,652 female participants aged 50 years or older without any history of tubo-ovarian cancer (S2 Fig).

We performed a retrospective evaluation of personal and first-degree family oncologic histories in surveyed All of Us female participants ≥50 years old with tubo-ovarian cancers compared to controls without tubo-ovarian cancer. In evaluating oncologic histories, we needed to aggregate some cancers in order to report participant counts, as All of Us prohibits the reporting of participant counts that are less than 20. We aggregated stomach, esophageal, colorectal and pancreatic cancers due to their being in the broader group of digestive cancers. Lung and kidney cancers were aggregated due to their combined participant count being high enough to report them together. The participant counts for bladder, bone, brain, eye, endocrine and head and neck cancers were low and thus aggregated along with the category of other cancers.

### Statistical analysis

The status of each reported personal and first-degree family cancer history was binarized. Self-reported race and date of birth were obtained from the demographic dataset. Age at survey collection was determined based on survey timestamps. Multivariable logistic regression analyses adjusting for age and self-reported race was performed using the RStudio application in the All of Us workspace (R version 4.6.1 (2026-06-24); Platform: x86_64-pc-linux-gnu; Running under: Ubuntu 24.04.4 LTS). (S1 Appendix).

#### Cohort for assessment of germline pathogenic variant status

We compared the prevalence of clinically actionable germline pathogenic/likely pathogenic variants in female participants (aged 50 years or older) with various cancers compared to control participants without personal or close family history of cancer. Only variants designated in the All of Us data explorer as ClinVar-classified pathogenic/likely pathogenic variants were included for evaluation.

##### Cases (cancers)

Our cohorts for cancers were based on condition codes associated with the cancers and self-reported personal history of the probed cancers. Participants were limited to female participants aged 50 years or more, with whole genome sequencing data available who had completed health history surveys. For cancers other than tubo-ovarian cancer, participants with condition codes associated with tubo-ovarian cancer as well as self-reported histories of ovarian cancer were excluded (S3 Fig).

##### Controls

Our control cohort included participants of female sex, aged ≥50 years with whole genome sequencing data available, who had completed health history surveys. Participants with condition codes associated with cancer and personal and/or close family history of cancer (i.e. mother, father, sibling, daughter, son or grandparent) were excluded. Our controls included 15,689 surveyed female participants 50 years or older with whole genome sequencing data and without personal or close family history of any cancer (S3 Fig).

NCCN guidelines recommend testing for *BRCA1, BRCA2, BRIP1, PALB2, RAD51C, RAD51D* and Lynch syndrome genes *(MLH1, MSH2, MSH6, PMS2 and EPCAM)* in those who meet ovarian cancer susceptibility testing criteria [13]. Due to the All of Us prohibition of the reporting of participant counts that are less than 20, we aggregated our assessment for germline pathogenic/likely pathogenic variants in these genes using biologically and clinically meaningful groupings. We assessed the homologous recombination DNA damage-repair pathway genes (*BRCA1, BRCA2, BRIP1, PALB2, RAD51C, RAD51D)* as a group and the DNA mismatch repair pathway genes *(MLH1, MSH2, MSH6 and PMS2)* as another group. The participant counts for pathogenic/likely pathogenic variants in *EPCAM* was 0 across all probed cancer cases as well as in the control group; *EPCAM* was thus excluded from the assessment.

## Results

For our institutional cohort, various search combinations to increase the chances of finding pathology reports from patients with high-grade serous carcinoma resulted in review of pathology reports from 1084 patients. After exclusion of cytology cases, biopsy only cases, surgical cases lacking synoptic reports, low-grade serous carcinoma cases, serous tubal intraepithelial lesion cases and endometrial serous carcinoma cases without concurrent tubo-ovarian high-grade serous carcinoma, 290 patients were included in our analyses.

Patients with early-stage high-grade serous carcinoma (N=46) ranged from 44 to 94 years old with an average age of 60.8 years. Late-stage patients (N=244) ranged from 22 to 87 years old with an average age of 62.6 years. There was no statistically significant difference in the ages, with most high-grade serous carcinoma patients being ≥50 years (84.8% early-stage and 89.9% late-stage). Our population of high-grade serous carcinoma patients were predominantly of European ancestry, but there was no significant difference in ancestry distribution between early and late-stage patients (S4 Fig).

Compared to late-stage high-grade serous carcinoma patients, early-stage patients were significantly more likely to have presented with abnormal vaginal bleeding (i.e. either abnormal uterine bleeding or post-menopausal bleeding) or to have been asymptomatic. The asymptomatic patients had their high-grade serous carcinomas discovered incidentally at risk-reducing salpingo-oophorectomy, opportunistic salpingectomy, or subsequent staging surgeries after cone/LEEP excision for Pap test-detected HPV-associated cervical cancer (S1 Table).

High-grade serous carcinoma patients had personal and first-degree family histories of a variety of non-ovarian cancers. Early-stage patients were significantly more likely to have personal histories of breast cancer (odds ratio [95% confidence interval]: 4.19 [1.72-10.0]; q=0.010) or concurrent independent primary endometrial carcinoma or atypical hyperplasia (13.2 [4.47-35.6]; q=0.002) than late-stage patients. However, there was no significant difference between early and late-stage patients in the reported personal histories of cancers other than breast or endometrial (q=0.86) (Table 1).

**Table 1:** Oncologic histories and germline pathogenic variant status in early versus late-stage tubo-ovarian high-grade serous carcinoma patients. GraphPad Prism (version 9.4.1) was used for statistical analysis; p values were calculated using Fisher’s exact test and then adjusted for false discovery rate using Benjamini, Krieger and Yekutieli two-stage linear step-up procedure with Q: 5% to yield adjusted p-values (q-values). Confidence intervals for odds ratio were computed using Baptista-Pike. ^&^ Breakdown of the concurrent independent primary endometrial pathologies in the 15 patients: 7 with endometrial endometrioid adenocarcinoma (one FIGO grade 1, three FIGO grade 2 and three FIGO grade 3); 7 with endometrial atypical hyperplasia and 1 with endometrial serous carcinoma. The concurrent endometrial cancers were confirmed to be independent primaries by morphology and/or immunohistochemical stains showing the endometrial cancers to be WT-1 negative (with the high-grade serous carcinomas being WT-1 positive). ^#^Other genes with germline pathogenic variants included: *MUTYH, BARD1, RAD51D, RAD51C, PALB2* and *PMS2.*Abbreviations: CI: confidence interval

|  | **Early-stage (N=46)** | **Late-stage (N=241)** | Odds ratio<br>[95% CI] | p-value | q-value |
|---|---|---|---|---|---|
| Concurrent independent primary endometrial cancer/endometrial atypical hyperplasia<sup>&</sup> | 10 (21.7%) | 5 (2.1%) | 13.2 [4.47, 35.6] | <0.001*** | 0.002** |
| Personal history of breast cancer | 10 (21.7%) | 15 (6.2%) | 4.19 [1.72, 10.0] | 0.002** | 0.010* |
| Personal history of other cancers – cervical, skin, thyroid, lymphoma/leukemia, appendiceal neuroendocrine tumor, bone, urothelial, colorectal, eye, lung | 6 (13%) | 30 (12.4%) | 1.06 [0.43, 2.69] | >0.99 | 0.86 |
| Personal history of any cancer (except tubo-ovarian and prostate) | 19 (41.3%) | 42 (17.4%) | 3.33 [1.68, 6.33] | <0.001*** | 0.005** |
|  | Early-stage (N=46) | Late-stage (N=235) |  |  |  |
| First-degree family history: breast cancer | 15 (32.6%) | 40 (17.0%) | 2.36 [1.16, 4.64] | 0.024* | 0.07 |
| First-degree family history: ovarian cancer | 9 (19.6%) | 19 (8.1%) | 2.77 [1.14, 6.26] | 0.028* | 0.07 |
| First-degree family history: endometrial cancer | 4 (8.7%) | 5 (2.1%) | 4.38 [1.29, 15.3] | 0.043* | 0.07 |
| First-degree family history: pancreatic cancer | 1 (2.2%) | 10 (4.3%) | 0.5 [0.04, 3.05] | >0.99 | 0.86 |
| First-degree family history: prostate cancer | 4 (8.7%) | 18 (7.7%) | 0.84 [0.25, 2.80] | >0.99 | 0.86 |
| First-degree family history: gastric cancer | 1 (2.2%) | 5 (2.1%) | 1.02 [0.09, 7.76] | >0.99 | 0.86 |
| First-degree family history: lung cancer | 4 (8.7%) | 18 (7.7%) | 1.15 [0.40, 3.29] | 0.77 | 0.86 |
| First-degree family history: cervical cancer | 0 (0%) | 2 (0.9%) | 0.00 [0.00, 11.1] | >0.99 | 0.86 |
| First-degree family history: thyroid cancer | 0 (0%) | 3 (1.3%) | 0.00 [0.00, 5.93] | >0.99 | 0.86 |
| First-degree family history: skin cancer | 3 (6.5%) | 14 (6.0%) | 1.10 [0.32, 3.98] | 0.75 | 0.86 |
| First-degree family history: any cancer | 30 (65.2%) | 134 (57.0%) | 1.41 [0.74, 2.73] | 0.33 | 0.49 |
|  | Early-stage (N=46) | Late-stage (N=241) |  |  |  |
| Personal and/or first-degree family history of any cancer (except personal history of tubo-ovarian or prostate) | 35 (76.1%) | 147 (61.0%) | 2.04 [0.98, 4.27] | 0.066 | 0.11 |
| **Germline pathogenic variants assessed on clinical panels** | Early-stage (N=38) | Late-stage (N=202) | Odds ratio [95% CI] | p-value |  |
| Germline *BRCA1/BRCA2* pathogenic variants | 12 (31.6%) | 30 (14.9%) | 2.65 [1.18, 5.68] | 0.019* | 0.07 |
| Germline other pathogenic variants<sup>#</sup> | 4 (10.5%) | 5 (2.5%) | 4.64 [1.35, 16.5] | 0.038* | 0.08 |

Among the 61 high-grade serous carcinoma patients with personal histories of non-tubo-ovarian cancer, the other cancers occurred prior to the high-grade serous carcinoma cancer diagnosis in the majority of patients (46 of 61; 75.4%) (S2 Table).

There were 42 high-grade serous carcinoma patients (12 early-stage and 30-late-stage) with germline pathogenic variants in *BRCA1* or *BRCA2*. Among these patients, early-stage patients with personal cancer histories all had personal histories of breast cancer, while late-stage patients had more varied personal oncologic histories including breast, endometrial, urothelial, optic glioma, lymphoma and thyroid cancer. Similarly, first-degree family oncologic histories included a variety of cancers in late-stage patients, while early-stage patients predominantly had first-degree family histories of breast and ovarian cancers. Risk-reducing salpingo-oophorectomy was significantly associated with early-stage disease (q=0.008). Among patients who underwent risk-reducing salpingo-oophorectomy, their *BRCA1* or *BRCA2* germline pathogenic variants were discovered as a result of personal histories of breast cancer in 6 of 7 (85.7%). The one risk-reducing salpingo-oophorectomy patient without personal history of breast cancer discovered her pathogenic variant as a result of a first-degree relative undergoing commercial genetic testing outside of a health care setting (Table 2).

**Table 2:** Oncologic histories in early versus late-stage tubo-ovarian high-grade serous carcinoma patients with germline pathogenic variants in *BRCA1* or *BRCA2*. GraphPad Prism (version 9.4.1) was used for statistical analysis; p values were calculated using Fisher’s exact test and then adjusted for false discovery rate using Benjamini, Krieger and Yekutieli two-stage linear step-up procedure with Q: 5% to yield adjusted p-values (q-values).

|  | **Early-stage (N=12)** | **Late-stage (N=30)** | p-value | q-value |
|---|---|---|---|---|
| Concurrent independent primary endometrial cancer/endometrial atypical hyperplasia | 1 (8.3%) | 1 (3.3%) | 0.50 | 0.59 |
| Personal history of breast cancer | 5 (41.7%) | 5 (16.7%) | 0.12 | 0.49 |
| Personal history of other cancers – urothelial, optic glioma, thyroid, lymphoma | 0 (0%) | 5 (16.7%) | 0.30 | 0.59 |
| Personal history of any cancer (except tubo-ovarian and prostate) | 5 (41.7%) | 9 (30%) | 0.49 | 0.59 |
| First-degree family history: breast or ovarian cancer | 8 (66.7%) | 12 (40%) | 0.18 | 0.49 |
| First-degree family history: other cancer - prostate, lung, lymphoma, multiple myeloma, skin, mesothelioma, endometrial, cervical, stomach, unspecified | 3 (25%) | 12 (40%) | 0.49 | 0.59 |
| First-degree family history: any cancer | 8 (66.7%) | 21 (70%) | >0.99 | 0.93 |
| Personal and/or first-degree family history of any cancer (except personal history of tubo-ovarian or prostate) | 9 (75%) | 23 (76.7%) | >0.99 | 0.93 |
| Variant discovered prior to high-grade serous carcinoma diagnosis i.e. patients who underwent risk-reducing salpingo-oophorectomy; 6 of 7 with personal histories of breast cancer | 6 (50%) | 1 (3.3%) | 0.001** | 0.008** |

The All of Us controlled tier dataset v9 includes 467,818 participants with female sex assigned at birth, of which 273,146 are 50-120 years old. Of these, 1,287 had condition codes associated with tubo-ovarian cancer, available whole genome sequencing data and filled out personal cancer health history surveys with reported personal histories of ovarian cancer while 99,652 met other inclusion criteria but had neither tubo-ovarian cancer condition codes nor reported personal history of ovarian cancer.

Despite limiting our All of Us cohorts to female participants aged ≥50 years, participants with tubo-ovarian cancers were more likely than controls to be aged ≥65 years (1.26 [1.12, 1.41]; p<0.001) (S5 Fig).

Upon multivariable logistic regression analysis adjusting for age and self-reported race, All of Us participants with tubo-ovarian cancers were more likely to report personal histories of nearly all probed cancers, skin cancer being the exception. Notably, the odds ratios of personal histories of endometrial (8.32 [6.72, 10.3]; p<0.001), cervical (6.75 [5.65, 8.06]; p<0.001), thyroid (2.20 [1.62, 2.99]; p<0.001), stomach/esophageal/colorectal/pancreatic (2.35 [1.71, 3.23]; p<0.001) and lung/kidney (1.87 [1.30, 2.70]; p<0.001) cancers were higher than that of breast cancer (1.45 [1.24, 1.71]; p<0.001) (Table 3; Fig 1).

**Table 3:**
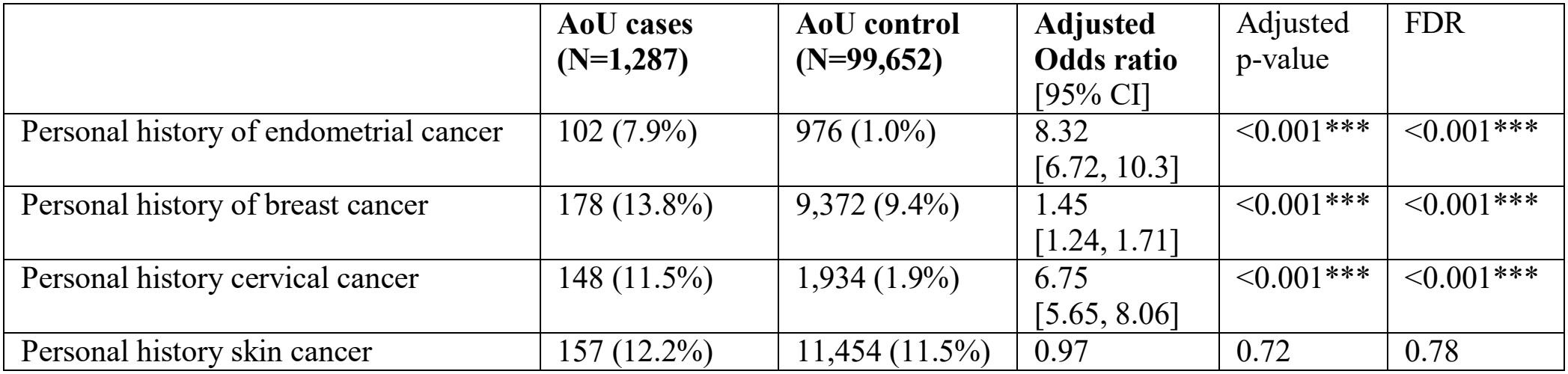
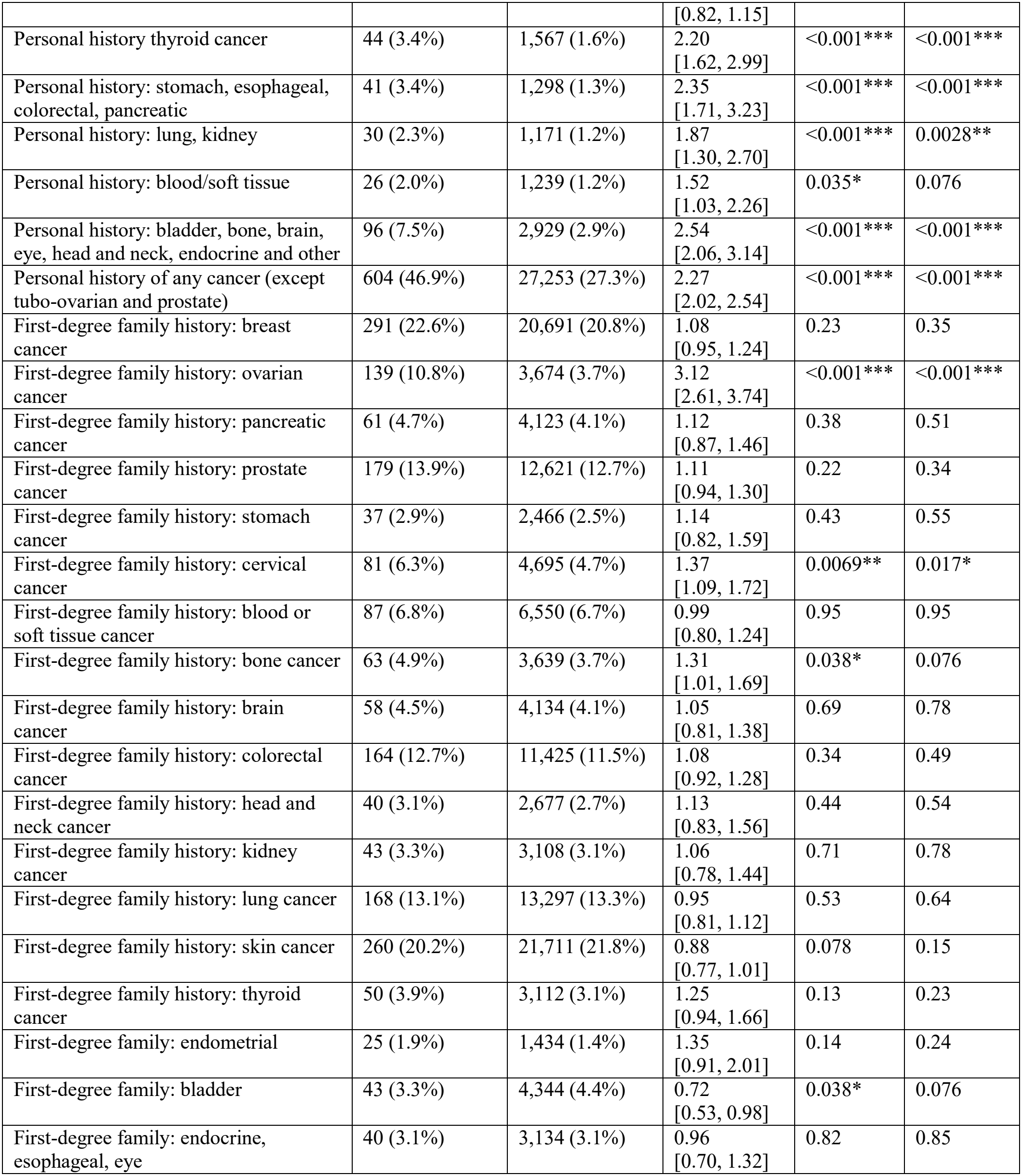
Oncologic histories in surveyed All of Us female participants ≥50 years old with tubo-ovarian cancer (cases) compared to female participants ≥50 years old without tubo-ovarian cancer (controls). Multivariable logistic regression analyses adjusting for age and self-reported race was performed using the RStudio application in the All of Us workspace (R version 4.6.1 (2026-06-24); Platform: x86_64-pc-linux-gnu; Running under: Ubuntu 24.04.4 LTS). False discovery rate (FDR) analysis was performed using Benjamin Hochberg method.

**Fig 1.**
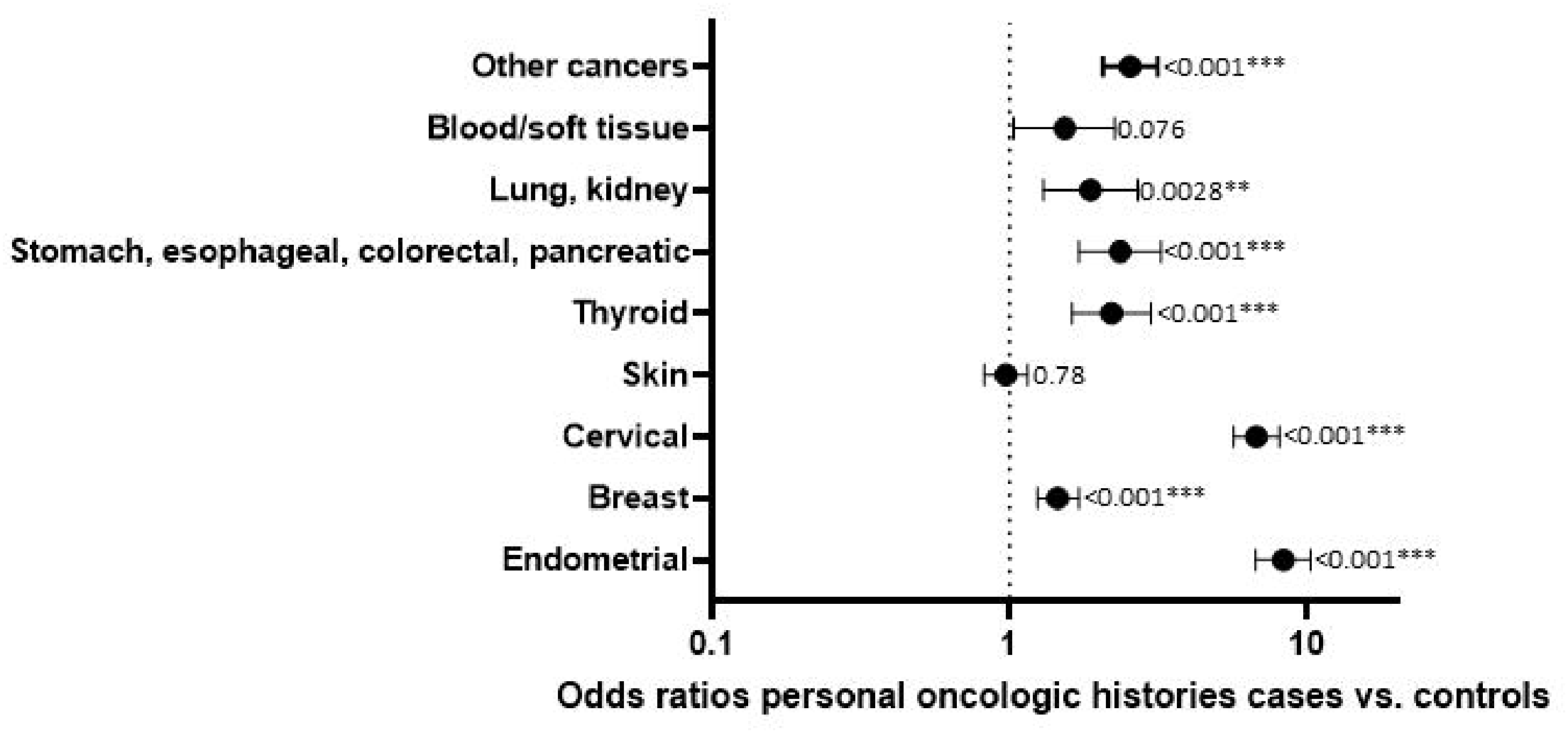
Forest plot of odds ratios of personal oncologic histories. Odds ratios of personal cancer histories in All of Us participants with tubo-ovarian cancer compared to controls without tubo-ovarian cancer

All of Us participants with tubo-ovarian cancers were significantly more likely than controls to report first-degree family histories of ovarian and cervical cancers (Table 3; Fig 2).

**Fig 2.**
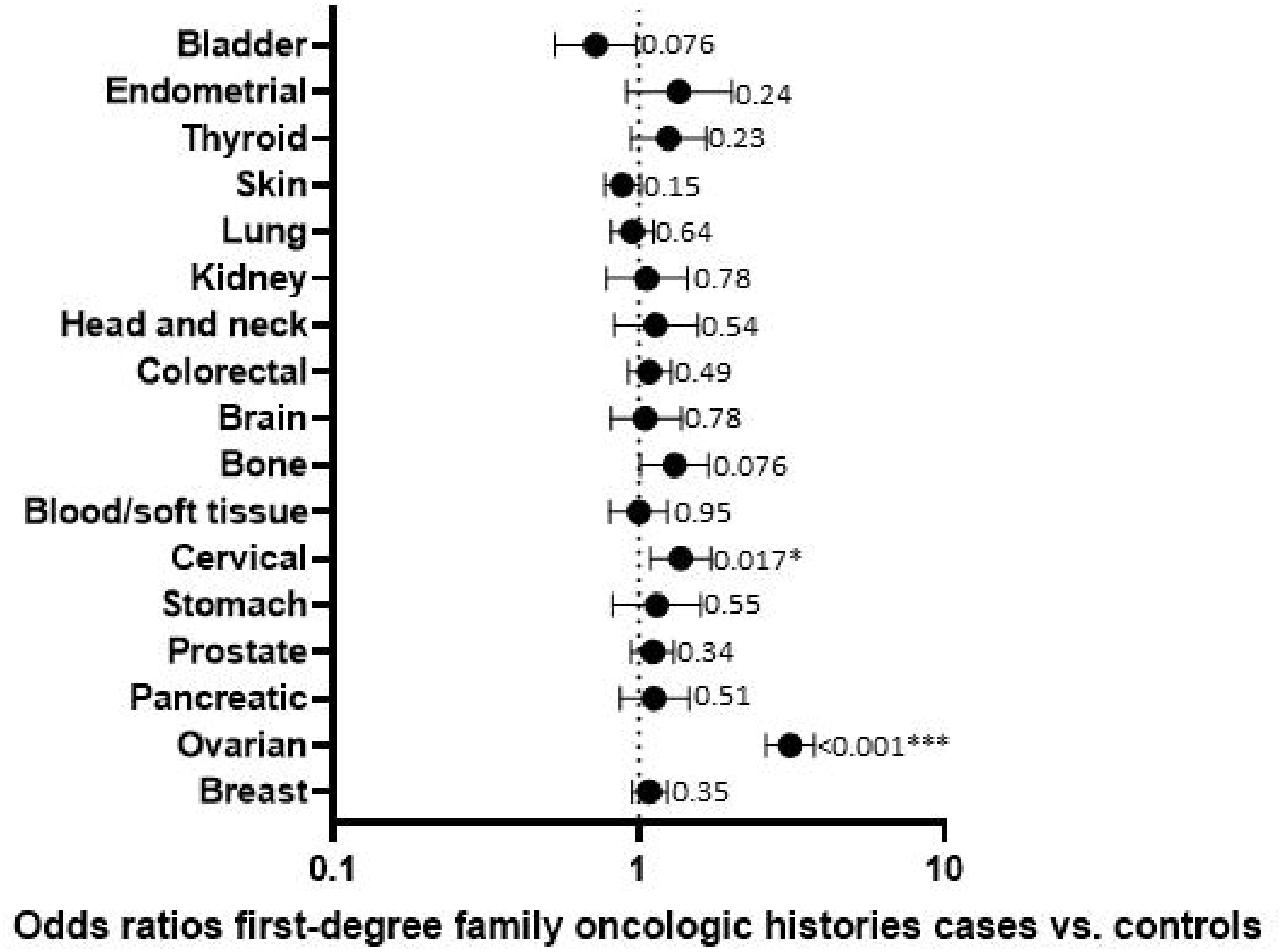
Forest plot of odds ratios of first-degree family oncologic histories. Odds ratios of first-degree family cancer histories in All of Us participants with tubo-ovarian cancer compared to controls without tubo-ovarian cancer

Clinically significant germline pathogenic variants were more prevalent in All of Us participants with various cancers. Importantly, germline pathogenic/likely pathogenic variants in *BRCA1, BRCA2, BRIP1, PALB2, RAD51C, RAD51D*, the discovery of which could trigger recommendations for risk-reducing salpingo-oophorectomy, were significantly associated with all the probed cancers (Table 4; Fig 3).

**Table 4:** Germline (SNP/INDEL) pathogenic or likely pathogenic variant distribution in surveyed whole-genome sequenced All of Us female participants ≥50 years old with various cancers (cases) compared to female participants ≥50 years old without personal or first-degree family history of any cancer (controls). GraphPad Prism (version 9.4.1) was used for statistical analysis; p values were calculated using Fisher’s exact test and then adjusted for false discovery rate using Benjamini, Krieger and Yekutieli two-stage linear step-up procedure with Q: 5% to yield adjusted p-values (q-values). Confidence intervals for odds ratio were computed using Woolf logit interval. ## Odds ratios not reported as cell counts are ≤20.

|  | **Genes in which pathogenic variants trigger risk-reducing salpingo-oophorectomy recommendation: *BRCA1, BRCA2, BRIP1, PALB2, RAD51C, RAD51D*** | Odds ratio [95% CI] Compared to controls | q-value | **Lynch syndrome genes – pathogenic variants may result in hysterectomy/ bilateral salpingo-oophorectomy recommendation: *MLH1, MSH2, MSH6, PMS2*** | Odds ratio [95% CI] Compared to controls | q-value |
|---|---|---|---|---|---|---|
| Controls (N=15,689) | 68 (0.4%) |  |  | 45 (0.3%) |  |  |
| Ovarian cancer (N=1,342) | 110 (8.5%) | 20.5<br>[15.0, 27.9] | <0.001*** | ≤20 | ## | 0.013* |
| Endometrial cancer<br>(N=2,299) | 38 (1.7%) | 3.86<br>[2.58, 5.74] | <0.001*** | 59 (2.6%) | 9.16<br>[6.19, 13.6] | <0.001*** |
| Cervical cancer (N=2,512) | 27 (1.2%) | 2.50<br>[1.61, 3.85] | <0.001*** | ≤20 | ## | 0.013* |
| Breast cancer (N=11,652) | 423 (3.6%) | 8.65<br>[6.69, 11.2] | <0.001*** | 50 (0.4%) | 1.49<br>[1.00, 2.23] | 0.055 |
| Pancreatic, stomach or esophageal cancer (N=697) | 23 (3.3%) | 7.84<br>[4.86, 12.7] | <0.001*** | ≤20 | ## | 0.055 |
| Colorectal cancer (N=1,959) | ≤20 | ## | 0.0095** | 61 (3.1%) | 11.2<br>[7.60, 16.5] | <0.001*** |
| Lung or kidney cancer (N=1,892) | 28 (1.5%) | 3.45<br>[2.18, 5.39] | <0.001*** | ≤20 | ## | 0.064 |
| Thyroid cancer (N=1,983) | 25 (1.3%) | 2.93<br>[1.83, 4.61] | <0.001*** | ≤20 | ## | 0.30 |
| Skin cancer<br>(N=15,379) | 157 (1.0%) | 2.37<br>[1.79, 3.14] | <0.001*** | 77 (0.5%) | 1.75<br>[1.20, 2.55] | 0.0063** |
| Leukemia/ lymphoma N=2,112) | 20 (0.9%) | 2.20<br>[1.34, 3.58] | 0.0047** | ≤20 | ## | 0.18 |
| Sarcoma, bone, brain or head and neck cancer (N=7,220) | 85 (1.2%) | 2.74<br>[1.99, 3.75] | <0.001*** | 30 (0.4%) | 1.45<br>[0.92, 2.30] | 0.094 |

**Fig 3.**
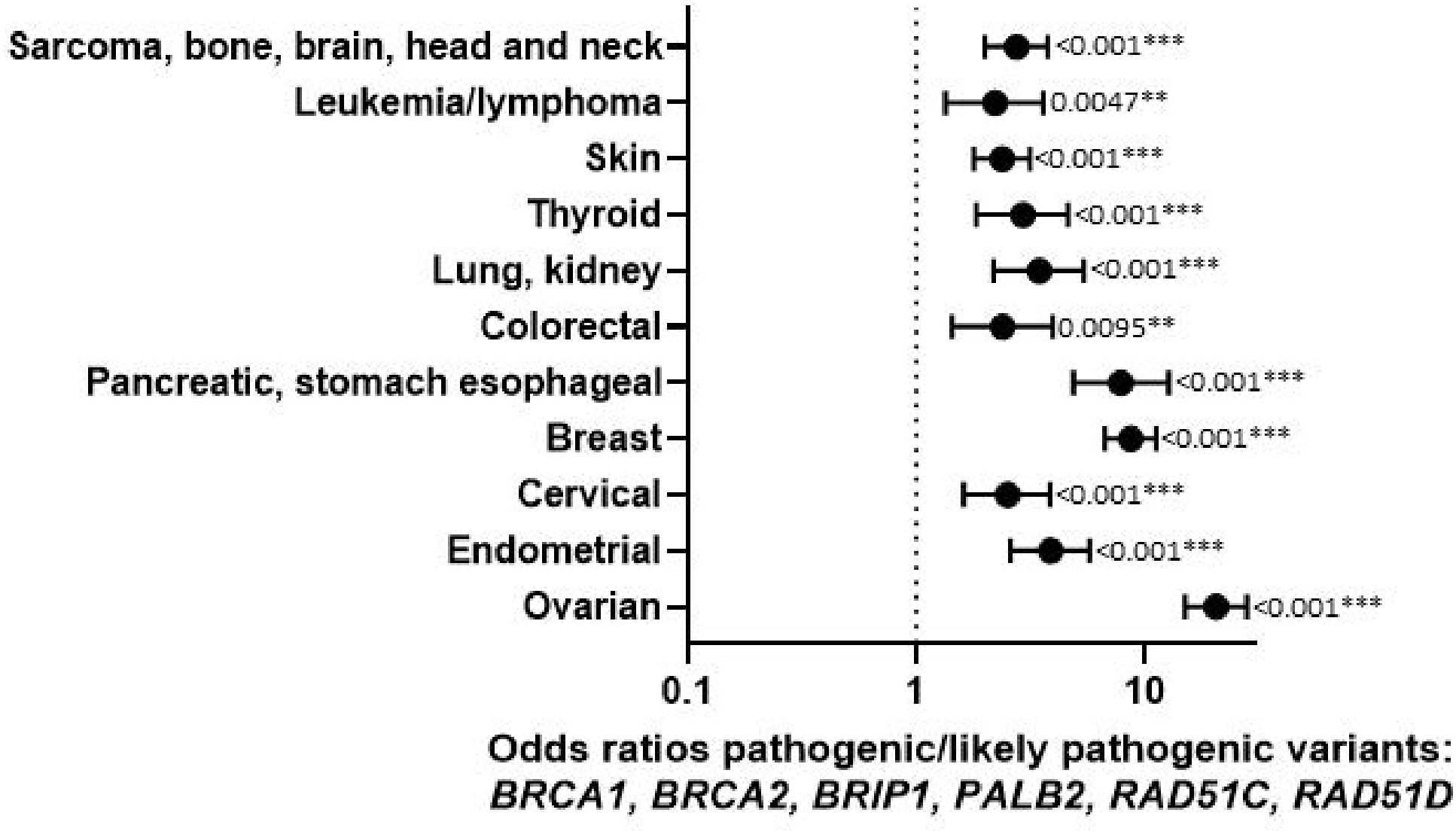
Forest plot of odds ratios of germline pathogenic/likely pathogenic variants in homologous recombination repair genes. Odds ratios of germline pathogenic/likely pathogenic variants in *BRCA1, BRCA2, BRIP1, PALB2, RAD51C* and *RAD51D* in All of Us participants with various cancers compared to controls without personal or close family history of any cancer.

Interestingly, germline pathogenic/likely pathogenic variants in Lynch syndrome genes were significantly associated not only with colorectal, endometrial and ovarian cancers, but also with cervical and skin cancers (Table 4; Fig 4).

**Fig 4.**
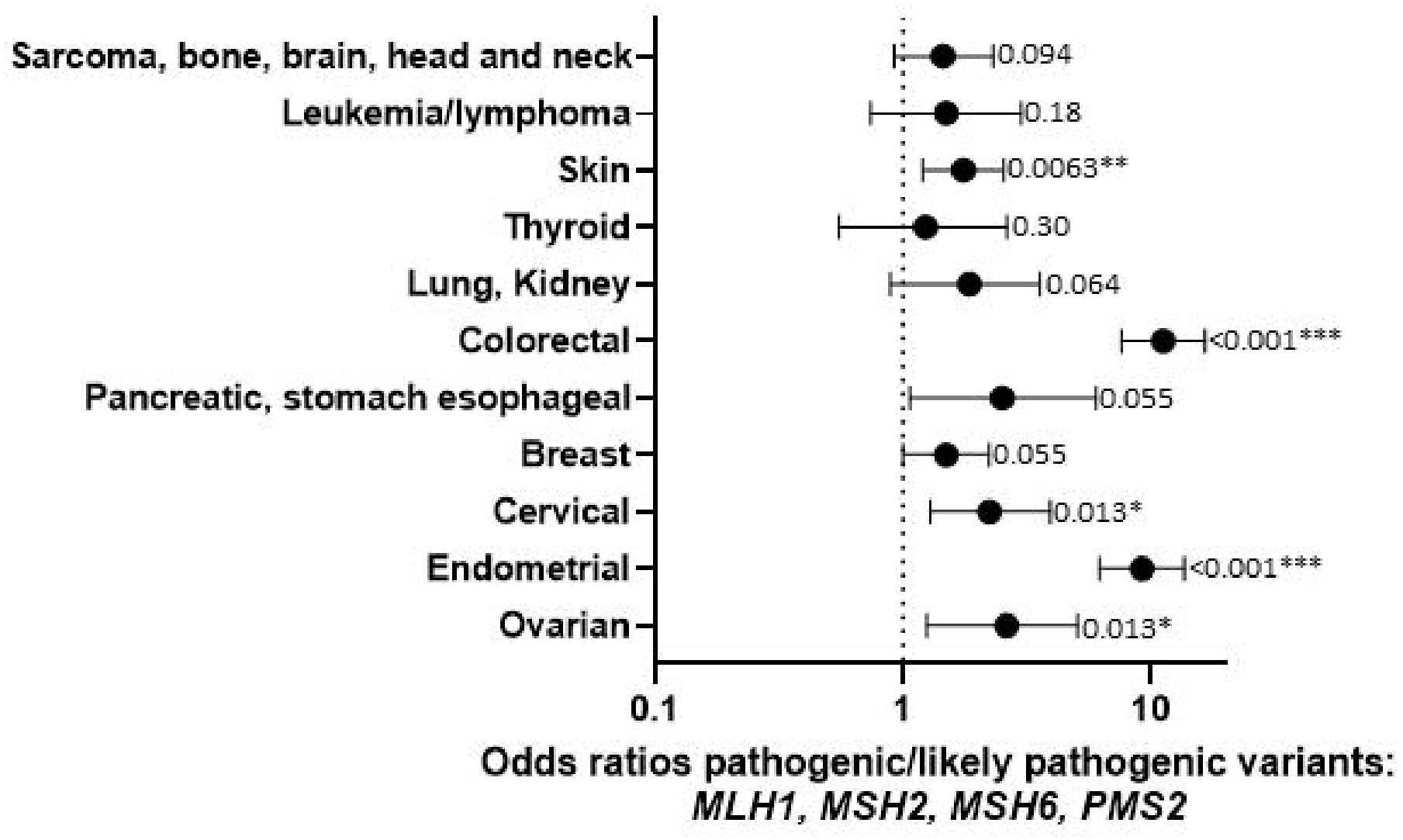
Forest plot of odds ratios of germline pathogenic/likely pathogenic variants in Lynch syndrome genes. Odds ratios of germline pathogenic/likely pathogenic variants in *MLH1, MSH2, MSH6* and *PMS2* in All of Us participants with various cancers compared to controls without personal or close family history of any cancer.

## Discussion

Current NCCN guidelines recommend testing for ovarian cancer susceptibility genes predominantly in individuals with personal and/or close family histories of breast, ovarian, prostate and pancreatic cancers. The primary objective of this study was to determine if oncologic histories prompting tubo-ovarian cancer risk assessment should potentially be broadened in females ≥50 years old.

First, to determine if broadening oncologic histories has the potential to affect diagnosis stage, we compared oncologic histories in early and late-stage high-grade serous patients at our institution. We found a significant association between early-stage high-grade serous carcinoma and concurrent endometrial cancer and personal history of breast cancer. The association between concurrent endometrial cancer and early-stage high-grade serous carcinoma is likely due to vaginal bleeding being the presenting symptom, with early-stage high-grade serous carcinoma being discovered upon hysterectomy and bilateral salpingo-oophorectomy for surgical management for the endometrial cancer. The association between breast cancer history and early-stage high-grade serous carcinoma is explained by risk-reducing salpingo-oophorectomy; six of the seven *BRCA1/2* patients who underwent risk-reducing salpingo-oophorectomy had breast cancer histories.

Risk-reducing salpingo-oophorectomy and opportunistic salpingectomy are the current validated tubo-ovarian cancer prevention and risk-reduction strategies. In a prospective multicenter cohort study of 2482 women with BRCA1 or BRCA2 pathogenic variants ascertained between 1974 and 2008, risk-reducing salpingo-oophorectomy was associated with lower all-cause mortality, lower breast cancer-specific mortality and lower ovarian cancer-specific mortality [8]. In a recent Canadian population-based cohort study evaluating ovarian cancer incidence in 57,941 women who had undergone opportunistic bilateral salpingectomy (either at hysterectomy for benign conditions or as a means of sterilization) compared to 138,898 women who had undergone comparator surgeries (i.e. hysterectomy without salpingectomy or tubal ligation for sterilization), opportunistic salpingectomy was associated with lower ovarian cancer risk [17].

Most women undergo opportunistic salpingectomy during reproductive age (often as a means of sterilization for satisfied parity); 68.4% of the women who underwent opportunistic salpingectomy in the Canadian study were less than 45 years old. However, as the American College of Obstetrics and Gynecology only began recommending opportunistic salpingectomy in 2013, there is a population of aging women at-risk for tubo-ovarian cancer, who did not have the opportunity for salpingectomy during their reproductive years. Identifying factors associated with increased tubo-ovarian cancer risk in the ≥50-year-old population, and potentially expanding the candidates for risk-reducing salpingo-oophorectomy, are thus important.

Our finding of a significant association between early-stage high-grade serous carcinoma, risk-reducing salpingo-oophorectomy and breast cancer history, but no significant difference between early and late-stage patients in personal and/or first-degree family oncologic histories (when all cancers were considered), including among patients with *BRCA1/2* pathogenic variants, suggests the awareness of tubo-ovarian cancer risk in patients with breast cancer may need to be expanded to include other cancers.

We compared All of Us participants with tubo-ovarian cancer to participants without cancer to determine the extent to which oncologic histories may be broadened. In comparison to controls, All of Us participants with tubo-ovarian cancer had significantly higher prevalence of personal histories of nearly all the probed cancers, with the exception of skin cancer. Notably, the odd ratios of personal histories of endometrial, cervical, thyroid, digestive, lung and kidney cancers were higher than the odds ratio of personal histories of breast cancer in participants with tubo-ovarian cancer. As current tubo-ovarian cancer risk assessment models (such as Tyrer-Cuzick [18–19], BRCAPro [20–21] and CanRisk [22]) incorporate breast cancer histories, our findings suggest personal histories of other cancers may similarly need to be incorporated into risk assessment models.

Finally, to determine if broader cancers are associated with clinically significant germline pathogenic variants, such as those that result in recommendations for risk-reducing salpingo-oophorectomy, we compared the prevalence of germline pathogenic variants in All of Us participants with various cancers compared to controls without personal or close family history of cancer. We found that compared to controls, there was a higher prevalence of pathogenic variants in *BRCA1, BRCA2, BRIP1, PALB2, RAD51C* and *RAD51D* in participants with the whole spectrum of evaluated cancers. *BRCA1, BRCA2, BRIP1, PALB2, RAD51C* and *RAD51D* are genes involved in the homologous recombination DNA damage-repair pathway [23]. Homologous recombination repair is the most high-fidelity of the five DNA damage repair pathways, responsible for the repair of double-strand breaks, the most critical of DNA errors [24]. As all dividing cells undergo homologous recombination repair of DNA damage, it is thus not too surprising that germline pathogenic variants in these genes are associated with cancers affecting a variety of organs, and are not limited to breast, ovarian and pancreatic cancers. Other studies have similarly shown that *BRCA1* and *BRCA2* pathogenic variants confer increased risk of not just breast, ovarian, prostate and pancreatic cancers, but also endometrial [25–26], cervical [27–29], thyroid [28], skin [28, 30], and other cancers [28, 31].

The majority (75.4%) of our high-grade serous carcinoma patients with histories of non-tubo-ovarian cancers were diagnosed with their non-tubo-ovarian cancers prior to their high-grade serous carcinoma diagnosis. As tubo-ovarian cancers are aggressive cancers currently lacking recommended screening and early detection tools, germline testing for pathogenic variants in *BRCA1, BRCA2, BRIP1, PALB2, RAD51C* and *RAD51D* in females diagnosed with non-tubo-ovarian cancers may represent an opportunity for identifying those at risk for tubo-ovarian cancer who may be candidates for risk-reducing salpingo-oophorectomy.

Given that a small percentage of All of Us participants without personal or family history of any cancer also carried pathogenic/likely pathogenic variants in *BRCA1, BRCA2, BRIP1, PALB2, RAD51C* and *RAD51D*, an argument may even be made for general population-based testing [32], but implementation requires supportive infrastructure [33–35].

### Strengths and weaknesses

The strengths of our study include the evaluation of two separate cohorts to determine the potential utility of broadening the oncologic histories included in tubo-ovarian cancer risk assessment. Evaluating our institutional high-grade serous carcinoma cohort data allowed us study the potential effect broadening oncologic histories may have on stage at diagnosis. The All of Us data analysis allowed us study the association between various types of cancers and germline pathogenic variants in panels of genes that are known to confer increased risk for tubo-ovarian cancer.

Our study nevertheless has several limitations. First, we were able to restrict our institutional cohort to high-grade serous carcinoma due to having full access to pathology reports. However, as we lacked access to pathology reports in the All of Us cohort, we had to evaluate the broader category of tubo-ovarian cancers, which likely also includes other histologic types. Second, as All of Us prohibits the reporting of participant counts that are less than 20, we needed to aggregate some cancers in order to report participant counts. Third, our finding of associations between tubo-ovarian cancer and various malignancies do not necessarily indicate shared hereditary predisposition as surveillance bias, recall bias, incomplete or inaccurate self-reported family cancer histories, treatment-related malignancies, metastasis and misclassification of cancer diagnoses are considerations. However, as we did observe increased prevalence of germline pathogenic variants in *BRCA1, BRCA2, BRIP1, PALB2, RAD51C* and *RAD51D* across the spectrum of probed malignancies, and given the lack of available tubo-ovarian cancer screening strategies, a cancer diagnosis and interaction with an oncologist presents an opportunity for evaluating for germline pathogenic variants in these genes to assess tubo-ovarian cancer risk and determine risk-reducing salpingo-oophorectomy candidacy. Last, our study is retrospective and therefore mainly hypothesis generating, with the need for validation of our findings in prospective cohorts.

## Conclusions

We aimed to determine the potential utility of broadening the oncologic histories that prompt tubo-ovarian cancer risk assessment and found tubo-ovarian cancer to be associated with personal histories of a variety cancers, with histories of endometrial, cervical, thyroid, digestive, lung and kidney cancers having higher odds ratios than histories of breast cancer. The prevalence of germline pathogenic/likely pathogenic variants in *BRCA1, BRCA2, BRIP1, PALB2, RAD51C* and *RAD51D* were also higher in a broader variety of cancers than the cancers that currently trigger testing for pathogenic variants in these genes. Broadening the oncologic histories prompting tubo-ovarian cancer risk assessment may thus potentially be beneficial and warrants prospective studies.

## Data Availability

Data produced from our institutional analysis are available upon reasonable request to the authors. Data from the All of Us analysis requires registration with the All of Us research program available at https://www.nih.gov/allofus

## Acknowledgement

The authors would like to thank the All of Us research program and all its participants.

## Supporting information

**S1 Fig. Study design of the UCSD cohort.**

**S2 Fig. Study design of the All of Us cohort probed for personal and first-degree family oncologic histories.**

**S3 Fig. Study design of the All of Us cohort probed for germline pathogenic variants.**

**S4 Fig. Age and ancestry distribution of the UCSD cohort.**

**S5 Fig. Age and race distribution of the All of Us cohort probed for personal and first-degree family oncologic histories**

**S1 Table. Clinical presentation in early versus late-stage high-grade serous carcinoma patients.**

**S2 Table. Analysis of relative timing of oncologic histories in the 61 high-grade serous carcinoma patients with additional cancers.**

**S1 Appendix. Coding used for logistic regression analysis of All of Us oncologic histories cohort**

