## Supplemental Table 1 for "Oncologic histories associated with tubo-ovarian cancer"

|  | **Early-stage (N=46)** | **Late-stage (N=241)** | Odds ratio  [95% CI] | p-value |
| --- | --- | --- | --- | --- |
| Abnormal vaginal bleeding (AUB/PMB) | 14 (30.4%) | 17 (7.1%) | 5.77 [2.63, 12.1] | <0.001 |
| Abdominopelvic mass-associated symptoms | 24 (52.2%) | 212 (88%) | 0.15 [0.07, 0.30] | <0.001 |
| Asymptomatic | 8 (17.4%) | 2 (0.83%) | 25.2 [5.7, 119.1] | <0.001 |

S1 Table: Clinical presentation in early versus late-stage high-grade serous carcinoma patients. The reasons for surgery in the 10 asymptomatic patients included: risk-reducing salpingo-oophorectomy due to BRCA1/2 pathogenic variants in 6 patients (5 discovered due to personal histories of breast cancer; 1 discovered at commercial genetic testing); opportunistic salpingectomy at prolapse surgery in 1 patient; subsequent staging surgery after cone/LEEP excision for Pap test-detected early-stage (FIGO stage 1) HPV-associated cervical cancer in 3 patients. AUB: Abnormal uterine bleeding; PMB: postmenopausal bleeding
