## Supplemental Table 2 for "Oncologic histories associated with tubo-ovarian cancer"

|  | **Early-stage (N=19)** | **Late-stage (N=42)** | **Overall (N=61)** |
| --- | --- | --- | --- |
| **Cancers occurred prior to high-grade serous carcinoma diagnosis** | 11 (57.9%) | 35 (83.3%) | 46 (75.4%) |
| **Cancers diagnosed at the time of high-grade serous carcinoma diagnosis** | 8 (42.1%) | 3 (7.1%) | 11 (18.0%) |
| **Cancers diagnosed after high-grade serous carcinoma diagnosis** | 0 (0%) | 4 (9.5%) | 4 (6.6%) |

S2 Table: Analysis of relative timing of oncologic histories in the 61 high-grade serous carcinoma patients with additional cancers. Some patients had more than one additional cancer e.g. some patients had concurrent independent primary endometrial cancers as well as histories of breast cancer; the timing of their earliest cancer was used for the table.
