## Supplemental Figures for "Oncologic histories associated with tubo-ovarian cancer"

### Slide 1
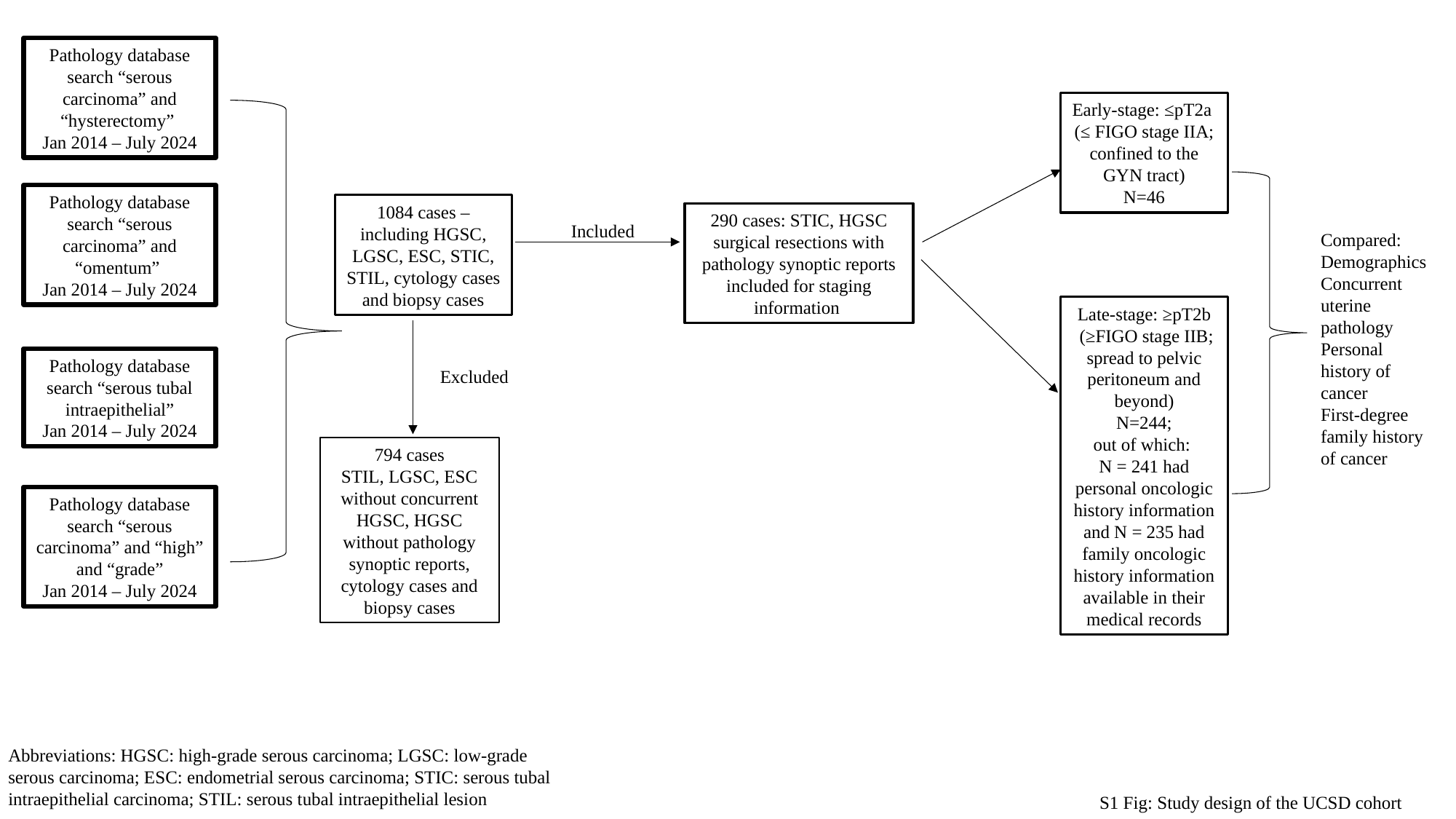

Pathology database search “serous carcinoma” and “hysterectomy”
Jan 2014 – July 2024
Early-stage: ≤pT2a
(≤ FIGO stage IIA; confined to the GYN tract)
N=46
Pathology database search “serous carcinoma” and “omentum”
Jan 2014 – July 2024
1084 cases – including HGSC, LGSC, ESC, STIC, STIL, cytology cases and biopsy cases
290 cases: STIC, HGSC surgical resections with pathology synoptic reports included for staging information
Included
Compared:
Demographics
Concurrent uterine pathology
Personal history of cancer
First-degree family history of cancer
Late-stage: ≥pT2b
 (≥FIGO stage IIB; spread to pelvic peritoneum and beyond)
N=244;
out of which:
N = 241 had personal oncologic history information and N = 235 had family oncologic history information available in their medical records
Pathology database search “serous tubal intraepithelial”
Jan 2014 – July 2024
Excluded
794 cases
STIL, LGSC, ESC without concurrent HGSC, HGSC without pathology synoptic reports, cytology cases and biopsy cases
Pathology database search “serous carcinoma” and “high” and “grade”
Jan 2014 – July 2024
Abbreviations: HGSC: high-grade serous carcinoma; LGSC: low-grade serous carcinoma; ESC: endometrial serous carcinoma; STIC: serous tubal intraepithelial carcinoma; STIL: serous tubal intraepithelial lesion
S1 Fig: Study design of the UCSD cohort

### Slide 2
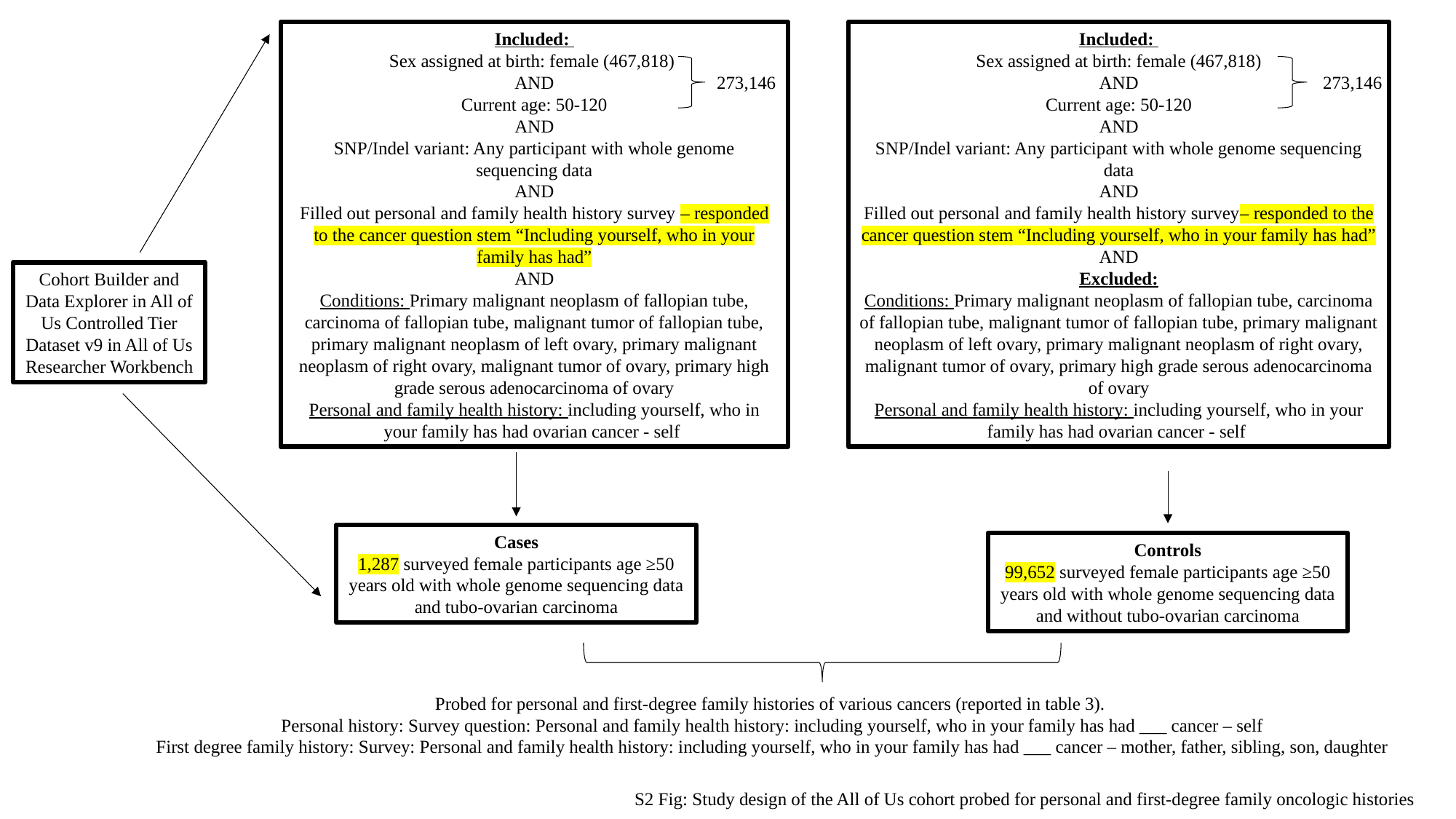

Included:
Sex assigned at birth: female (467,818)
AND
Current age: 50-120
AND
SNP/Indel variant: Any participant with whole genome sequencing data
AND
Filled out personal and family health history survey – responded to the cancer question stem “Including yourself, who in your family has had”
AND
Conditions: Primary malignant neoplasm of fallopian tube, carcinoma of fallopian tube, malignant tumor of fallopian tube, primary malignant neoplasm of left ovary, primary malignant neoplasm of right ovary, malignant tumor of ovary, primary high grade serous adenocarcinoma of ovary
Personal and family health history: including yourself, who in your family has had ovarian cancer - self
273,146
Included:
Sex assigned at birth: female (467,818)
AND
Current age: 50-120
AND
SNP/Indel variant: Any participant with whole genome sequencing data
AND
Filled out personal and family health history survey– responded to the cancer question stem “Including yourself, who in your family has had”
AND
Excluded:
Conditions: Primary malignant neoplasm of fallopian tube, carcinoma of fallopian tube, malignant tumor of fallopian tube, primary malignant neoplasm of left ovary, primary malignant neoplasm of right ovary, malignant tumor of ovary, primary high grade serous adenocarcinoma of ovary
Personal and family health history: including yourself, who in your family has had ovarian cancer - self
273,146
Cohort Builder and Data Explorer in All of Us Controlled Tier Dataset v9 in All of Us Researcher Workbench
Cases
1,287 surveyed female participants age ≥50 years old with whole genome sequencing data and tubo-ovarian carcinoma
Controls
99,652 surveyed female participants age ≥50 years old with whole genome sequencing data and without tubo-ovarian carcinoma
Probed for personal and first-degree family histories of various cancers (reported in table 3).
Personal history: Survey question: Personal and family health history: including yourself, who in your family has had ___ cancer – self
First degree family history: Survey: Personal and family health history: including yourself, who in your family has had ___ cancer – mother, father, sibling, son, daughter
S2 Fig: Study design of the All of Us cohort probed for personal and first-degree family oncologic histories

### Slide 3
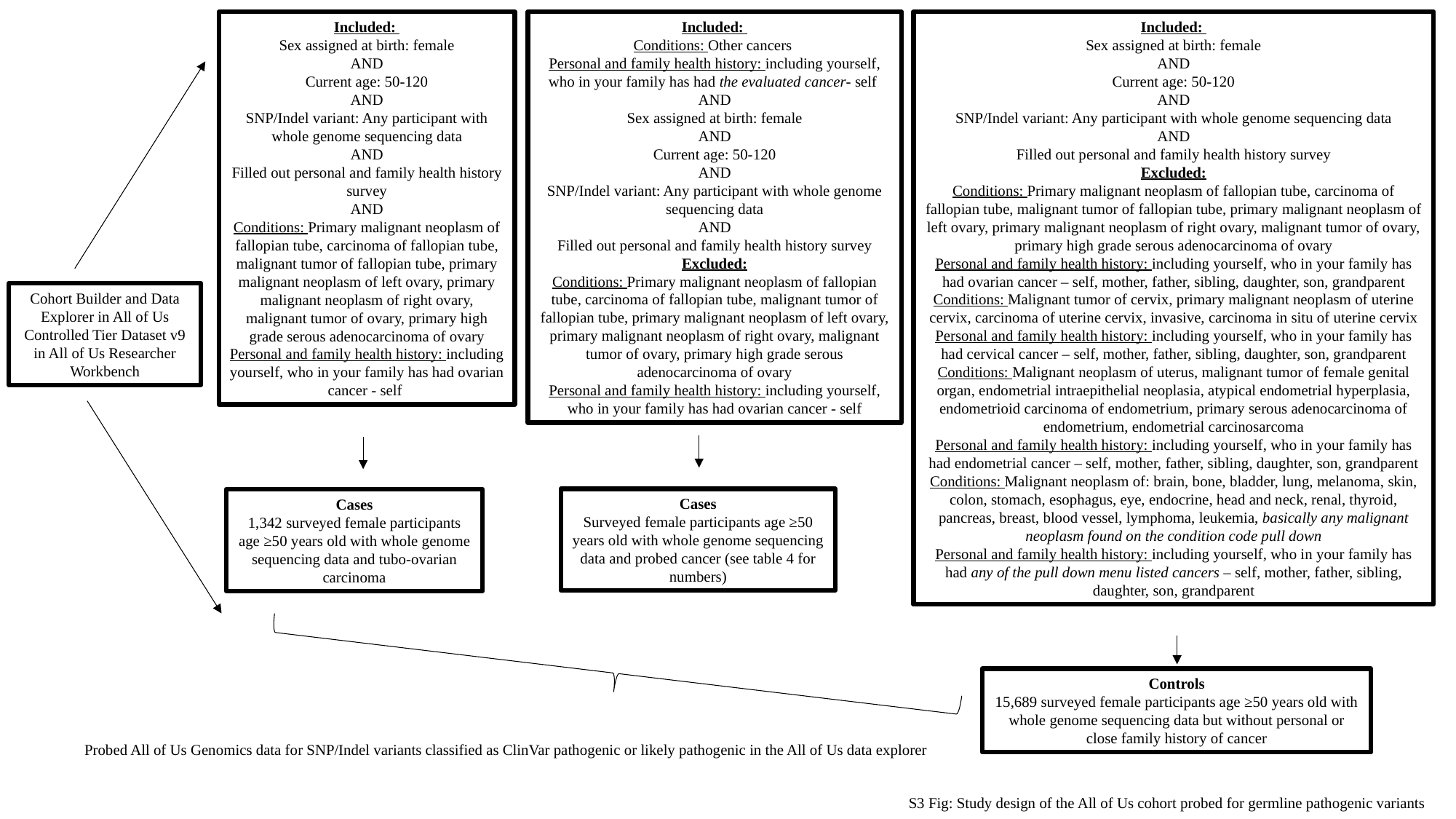

Included:
Sex assigned at birth: female
AND
Current age: 50-120
AND
SNP/Indel variant: Any participant with whole genome sequencing data
AND
Filled out personal and family health history survey
AND
Conditions: Primary malignant neoplasm of fallopian tube, carcinoma of fallopian tube, malignant tumor of fallopian tube, primary malignant neoplasm of left ovary, primary malignant neoplasm of right ovary, malignant tumor of ovary, primary high grade serous adenocarcinoma of ovary
Personal and family health history: including yourself, who in your family has had ovarian cancer - self
Included:
Conditions: Other cancers
Personal and family health history: including yourself, who in your family has had the evaluated cancer- self
AND
Sex assigned at birth: female
AND
Current age: 50-120
AND
SNP/Indel variant: Any participant with whole genome sequencing data
AND
Filled out personal and family health history survey
Excluded:
Conditions: Primary malignant neoplasm of fallopian tube, carcinoma of fallopian tube, malignant tumor of fallopian tube, primary malignant neoplasm of left ovary, primary malignant neoplasm of right ovary, malignant tumor of ovary, primary high grade serous adenocarcinoma of ovary
Personal and family health history: including yourself, who in your family has had ovarian cancer - self
Included:
Sex assigned at birth: female
AND
Current age: 50-120
AND
SNP/Indel variant: Any participant with whole genome sequencing data
AND
Filled out personal and family health history survey
Excluded:
Conditions: Primary malignant neoplasm of fallopian tube, carcinoma of fallopian tube, malignant tumor of fallopian tube, primary malignant neoplasm of left ovary, primary malignant neoplasm of right ovary, malignant tumor of ovary, primary high grade serous adenocarcinoma of ovary
Personal and family health history: including yourself, who in your family has had ovarian cancer – self, mother, father, sibling, daughter, son, grandparent
Conditions: Malignant tumor of cervix, primary malignant neoplasm of uterine cervix, carcinoma of uterine cervix, invasive, carcinoma in situ of uterine cervix
Personal and family health history: including yourself, who in your family has had cervical cancer – self, mother, father, sibling, daughter, son, grandparent
Conditions: Malignant neoplasm of uterus, malignant tumor of female genital organ, endometrial intraepithelial neoplasia, atypical endometrial hyperplasia, endometrioid carcinoma of endometrium, primary serous adenocarcinoma of endometrium, endometrial carcinosarcoma
Personal and family health history: including yourself, who in your family has had endometrial cancer – self, mother, father, sibling, daughter, son, grandparent
Conditions: Malignant neoplasm of: brain, bone, bladder, lung, melanoma, skin, colon, stomach, esophagus, eye, endocrine, head and neck, renal, thyroid, pancreas, breast, blood vessel, lymphoma, leukemia, basically any malignant neoplasm found on the condition code pull down
Personal and family health history: including yourself, who in your family has had any of the pull down menu listed cancers – self, mother, father, sibling, daughter, son, grandparent
Cohort Builder and Data Explorer in All of Us Controlled Tier Dataset v9 in All of Us Researcher Workbench
Cases
Surveyed female participants age ≥50 years old with whole genome sequencing data and probed cancer (see table 4 for numbers)
Cases
1,342 surveyed female participants age ≥50 years old with whole genome sequencing data and tubo-ovarian carcinoma
Controls
15,689 surveyed female participants age ≥50 years old with whole genome sequencing data but without personal or close family history of cancer
Probed All of Us Genomics data for SNP/Indel variants classified as ClinVar pathogenic or likely pathogenic in the All of Us data explorer
S3 Fig: Study design of the All of Us cohort probed for germline pathogenic variants

### Slide 4
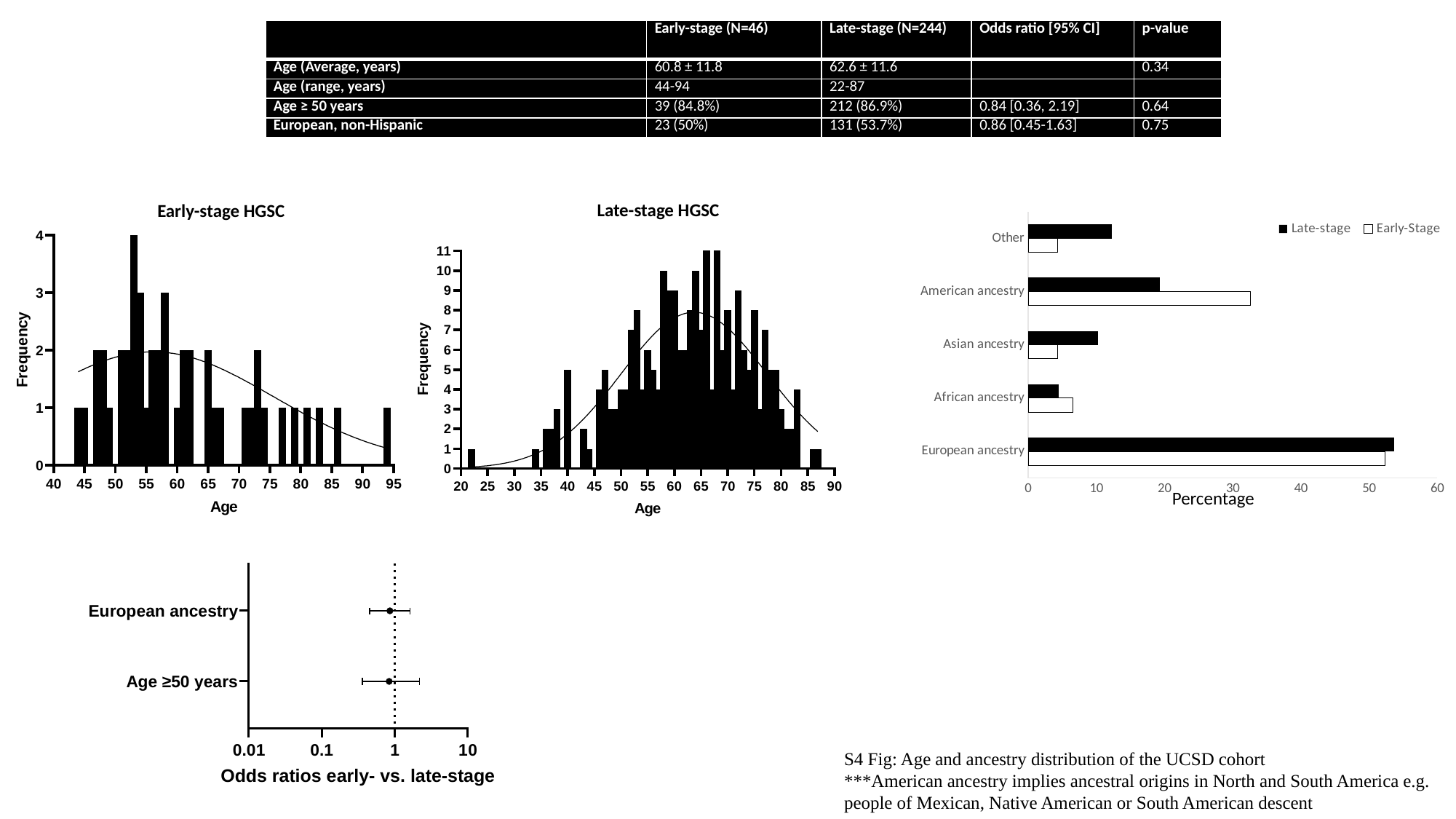

| | Early-stage (N=46) | Late-stage (N=244) | Odds ratio [95% CI] | p-value |
| --- | --- | --- | --- | --- |
| Age (Average, years) | 60.8 ± 11.8 | 62.6 ± 11.6 | | 0.34 |
| Age (range, years) | 44-94 | 22-87 | | |
| Age ≥ 50 years | 39 (84.8%) | 212 (86.9%) | 0.84 [0.36, 2.19] | 0.64 |
| European, non-Hispanic | 23 (50%) | 131 (53.7%) | 0.86 [0.45-1.63] | 0.75 |
Late-stage HGSC
Early-stage HGSC
#### Chart
| Category | Early-Stage | Late-stage |
|---|---|---|
| European ancestry | 52.3 | 53.7 |
| African ancestry | 6.5 | 4.5 |
| Asian ancestry | 4.3 | 10.2 |
| American ancestry | 32.6 | 19.3 |
| Other | 4.3 | 12.3 |Percentage
S4 Fig: Age and ancestry distribution of the UCSD cohort
***American ancestry implies ancestral origins in North and South America e.g. people of Mexican, Native American or South American descent

### Slide 5
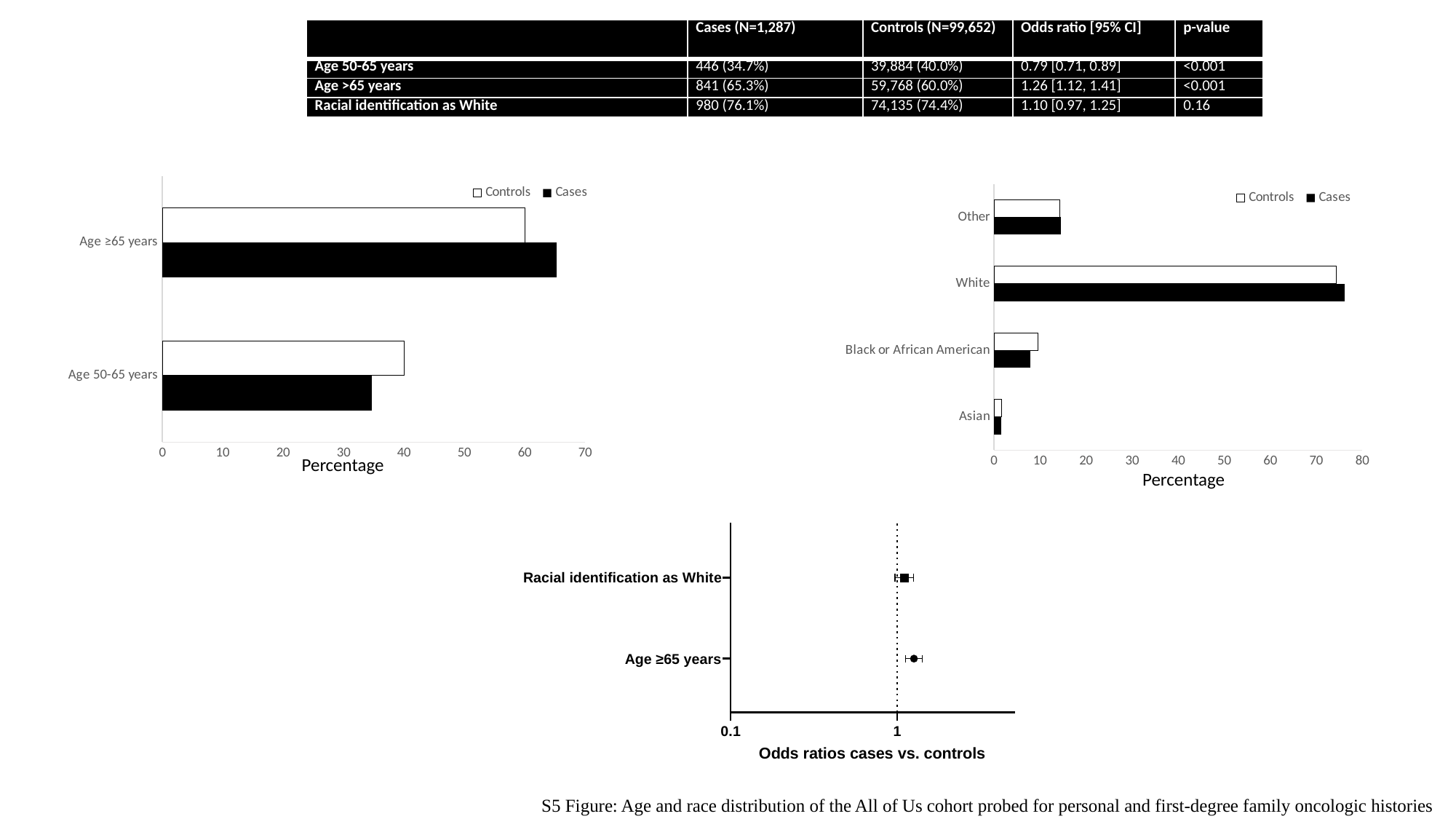

| | Cases (N=1,287) | Controls (N=99,652) | Odds ratio [95% CI] | p-value |
| --- | --- | --- | --- | --- |
| Age 50-65 years | 446 (34.7%) | 39,884 (40.0%) | 0.79 [0.71, 0.89] | <0.001 |
| Age >65 years | 841 (65.3%) | 59,768 (60.0%) | 1.26 [1.12, 1.41] | <0.001 |
| Racial identification as White | 980 (76.1%) | 74,135 (74.4%) | 1.10 [0.97, 1.25] | 0.16 |
#### Chart
| Category | Cases | Controls |
|---|---|---|
| Age 50-65 years | 34.7 | 40.0 |
| Age ≥65 years | 65.3 | 60.0 |Percentage
#### Chart
| Category | Cases | Controls |
|---|---|---|
| Asian | 1.6 | 1.7 |
| Black or African American | 7.8 | 9.6 |
| White | 76.1 | 74.4 |
| Other | 14.5 | 14.3 |Percentage
S5 Figure: Age and race distribution of the All of Us cohort probed for personal and first-degree family oncologic histories
